# Non-Attendance at Virtual and In-person Outpatient Appointments Among Children and Young People with a History of Asthma: an Observational Study

**DOI:** 10.64898/2026.12.15.26370520

**Authors:** Gabriele K Kerr, Benedict Hayhoe, Ana Luisa Neves

## Abstract

This study investigated attendance of virtual versus in-person consultations among children and young people (CYP) with asthma. Outpatient appointments of all specialties (April 2025 to March 2026) for 13,077 CYP (aged <25 years) in Northwest London were analysed using mixed-effects logistic regression, adjusting for patient characteristics. Of 62,640 appointments, 15.1% were virtual and 10.4% were missed. Odds of a virtual appointment increased with greater affluence (OR: 1.23, *P*=0.023) and recent asthma exacerbation (OR: 1.56, *P*<0.0001). Virtual appointments had lower non-attendance (7.0% vs 11.1%). Adjusted odds of non-attendance were 44.6% (95%CI: 38.8% to 49.9%) lower in virtual appointments, or 38.5% (95%CI: 31.8% to 44.5%, *P*<0.0001) lower after inverse probability of treatment weighting. Virtual and in-person appointment non-attendance increased with and was lower in the least versus most deprived quintile. In-person non-attendance was additionally higher among males, patients with recent asthma exacerbations, two or more additional long-term conditions, and Black or Mixed patients relative to White patients.

## Introduction

Missed outpatient appointments can result in delays in care and inefficient use of healthcare resources, potentially compromising patient safety and contributing to poorer health outcomes. Non-attendance may be particularly important for people with long-term conditions (LTCs), for whom regular outpatient care supports ongoing assessment and disease management.^1^ The most prevalent chronic condition in children and young people (CYP) is asthma,^2^ for which continued engagement with healthcare services is critical to support assessment, treatment optimisation, and self-management.^3^ Appointment non-attendance can disrupt care continuity and engagement, but is relatively common in CYP with asthma, with approximately 8–11% of appointments being missed in clinic-based studies.^4,5^ Previous research has identified a range of patient and disease-related characteristics associated with missed appointments.^6^

Virtual consultations, including telephone and video appointments, have the potential to reduce some of the practical barriers associated with attending outpatient care, including possible reduced travel costs and time away from school or work.^7^ However, virtual consultations may also introduce different barriers, including confidentiality and safeguarding concerns, lack of visual information, and patient or clinician preferences for in-person care.^8,9^ A qualitative study of adults with asthma attending a West London hospital clinic found that patients were doubtful that telephone consultations would improve access, describing concerns about communication and the lack of physical examination.^10^ Additionally, evidence from secondary and tertiary care for adults finds that certain sociodemographic groups are less likely to be offered or take up virtual appointments.^11^

Evidence from secondary care suggests that non-attendance may differ between virtual and in-person appointments, although findings vary according to patient and appointment characteristics. In a previous study using Northwest London Whole System Integrated Care (WSIC) data for the adult population, we found that virtual and in-person outpatient appointments had similar attendance overall and for follow-up appointments, whereas virtual first outpatient appointments were missed more frequently than in-person first appointments.^12^ We also observed substantial sociodemographic differences in non-attendance across appointment modalities: there was higher non-attendance at younger ages, with greater socioeconomic deprivation, and in Black, Mixed and ‘Other’ ethnic groups relative to White groups. These findings suggest that modality may be relevant to attendance, but that inequalities in non-attendance may persist irrespective of how care is delivered.

Understanding not only whether virtual appointments are associated with non-attendance, but also for whom this association is observed, is important when considering the implications of virtual care for patient safety and equity. To our knowledge, previous research has not examined the relationship between appointment modality and non-attendance among CYP with asthma, nor has it investigated if sociodemographic characteristics associated with non-attendance differ between virtual and in-person appointments in this population.

Using linked primary and secondary care data from Northwest London, this study examined outpatient appointment modality and non-attendance among CYP aged <25 years with a recorded history of asthma. We aimed to: (1) examine whether the likelihood of a virtual, compared with an in-person outpatient appointment varied according to patient sociodemographic characteristics; (2) assess whether appointment modality was associated with non-attendance after accounting for sociodemographic characteristics; and (3) examine whether non-attendance varied according to patient sociodemographic characteristics.

## Results

### Population characteristics

The study included 13,077 CYP with asthma with outpatient appointments between 1^st^ April 2025 and 31^st^ March 2026 (**Table 1**). The mean age of the study population was 15.6 (SD 5.4) years; 44.7% were female, and 32.1% were of a White ethnic background. Approximately a quarter (23.8%) lived in areas in the most deprived quintile (Index of Multiple Deprivation [IMD] Quintile 1) and the most common dwelling was a flat/apartment (41.6%). A quarter (23.0%, n=3,002) had at least one additional LTC and 12.6% (n=1,643) patients were recorded as having an asthma exacerbation within one year prior to an appointment.

**Table 1:** Characteristics of 13,077 CYP with asthma and their 62,640 outpatient appointments between 1^st^ April 2025 and 31^st^ March 2026.

|  | **Number of patients** | **Percentage of total patients (N=13,077)** | **Number of total appointments (N)** | **Percentage of total appointments (% of 62,640)** | **Number of virtual appointments (n)** | **Percentage of virtual appointments (% of 9,477)** | **Percentage of total appointments which were virtual (% of N)** | **Number of missed appointments (n)** | **Percentage of total appointments missed (% of N)** |
|---|---|---|---|---|---|---|---|---|---|
| Age group |  |  |  |  |  |  |  |  |  |
| <16 years | 6,965 | 53.3 | 31,432 | 50.2 | 4,643 | 49.0 | 14.8 | 2,767 | 8.8 |
| 16+ years | 6,112 | 46.7 | 31,208 | 49.8 | 4,834 | 51.0 | 15.5 | 3,776 | 12.1 |
| Gender |  |  |  |  |  |  |  |  |  |
| Female | 5,845 | 44.7 | 31,093 | 49.6 | 4,396 | 46.4 | 14.1 | 3,200 | 10.3 |
| Male | 7,230 | 55.3 | 31,486 | 50.3 | 5,070 | 53.5 | 16.1 | 3,338 | 10.6 |
| Other | * | * | 15 | 0.0 | * | * | * | * | * |
| Unknown | * | * | 46 | 0.1 | * | * | * | * | * |
| Ethnicity |  |  |  |  |  |  |  |  |  |
| White | 4,199 | 32.1 | 20,204 | 32.3 | 3,180 | 33.6 | 15.7 | 2,045 | 10.1 |
| Black | 1,975 | 15.1 | 10,749 | 17.2 | 1,730 | 18.3 | 16.1 | 1,363 | 12.7 |
| Mixed | 1,059 | 8.1 | 5,624 | 9.0 | 832 | 8.8 | 14.8 | 680 | 12.1 |
| Other Asian | 1,523 | 11.6 | 6,851 | 10.9 | 945 | 10.0 | 13.8 | 624 | 9.1 |
| Other ethnic groups | 1,892 | 14.5 | 8,708 | 13.9 | 1,333 | 14.1 | 15.3 | 889 | 10.2 |
| South Asian (Indian, Pakistani, Bangladeshi) | 2,426 | 18.6 | 10,501 | 16.8 | 1,457 | 15.4 | 13.9 | 942 | 9.0 |
| Not Stated or Unknown | * | * | * | * | * | * | * | * | * |
| IMD Quintile |  |  |  |  |  |  |  |  |  |
| 1 | 3,109 | 23.8 | 15,885 | 25.4 | 2,320 | 24.5 | 14.6 | 1,863 | 11.7 |
| 2 | 5,170 | 39.5 | 24,100 | 38.5 | 3,579 | 37.8 | 14.9 | 2,546 | 10.6 |
| 3 | 2,661 | 20.3 | 12,503 | 20.0 | 2,000 | 21.1 | 16.0 | 1,220 | 9.8 |
| 4 | 1,354 | 10.4 | 6,554 | 10.5 | 1,013 | 10.7 | 15.5 | 670 | 10.2 |
| 5 | 767 | 5.9 | 3,528 | 5.6 | 556 | 5.9 | 15.8 | 229 | 6.5 |
| Unknown | 16 | 0.1 | 70 | 0.1 | * | * | 12.9 | 15 | 21.4 |
| Property |  |  |  |  |  |  |  |  |  |
| Flat/Apartment | 5,445 | 41.6 | 26,731 | 42.7 | 3,936 | 41.5 | 14.7 | 3,064 | 11.5 |
| Detached | 365 | 2.8 | 1,455 | 2.3 | 243 | 2.6 | 16.7 | 129 | 8.9 |
| Other | 398 | 3.0 | 1,938 | 3.1 | 218 | 2.3 | 11.2 | 204 | 10.5 |
| Terraced | 2,998 | 22.9 | 17,780 | 28.4 | 2,816 | 29.7 | 15.8 | 1,688 | 9.5 |
| Semi-Detached | 3,723 | 28.5 | 13,887 | 22.2 | 2,111 | 22.3 | 15.2 | 1,364 | 9.8 |
| Unknown | 148 | 1.1 | 849 | 1.4 | 153 | 1.6 | 18.0 | 94 | 11.1 |
| Number of LTCs other than asthma |  |  |  |  |  |  |  |  |  |
| 0 | 10,075 | 77.0 | 41,163 | 65.7 | 5,915 | 62.4 | 14.4 | 4,132 | 10.0 |
| 1 | 1,894 | 14.5 | 12,775 | 20.4 | 2,022 | 21.3 | 15.8 | 1,304 | 10.2 |
| 2+ | 1,108 | 8.5 | 8,702 | 13.9 | 1,540 | 16.2 | 17.7 | 1,107 | 12.7 |

\*Numbers obscured due to primary or secondary suppression of counts <10.

### Appointment characteristics

There were 62,640 total outpatient appointments (including attended and missed) between 1^st^ April 2025 and 31^st^ March 2026, out of which 18,790 (30.0%) were first appointments and 43,850 (70.0%) were follow-up appointments. Of the 145 treatment specialties, the most common specialty was Child and Adolescent Psychiatry (n=4,784, 7.6%), followed by Paediatrics (n=4,678, 7.5%). The majority of appointments (74.1%) took place within a Northwest London Trust (Central and North West London, Chelsea and Westminster, Imperial, Hillingdon, and London Northwest).

### Patient sociodemographic factors associated with appointment modality

Of the 62,640 total appointments, 9,477 (15.1%) were virtual, including 17.7% (n=3,326) of first and 14.0% (n=6,151) of follow-up appointments. Over a third (n=4,612, 35.3%) of patients had at least one virtual appointment.

In multivariable hierarchical models with random intercepts for patient and treatment specialty (**Table 2**), odds of a virtual appointment were higher with age above ∼15 years (**Supplementary Figure S1**), a recent prior asthma exacerbation (OR: 1.56, *P*<0.0001), and for those living in the least deprived areas (IMD Quintile five), compared with those in the most deprived areas (IMD Quintile one) (OR: 1.23, *P*=0.023). Odds were lower for patients with one additional LTC (OR: 0.88, *P*=0.015) compared to those with none. There were no differences detected by gender or property type.

**Table 2:**
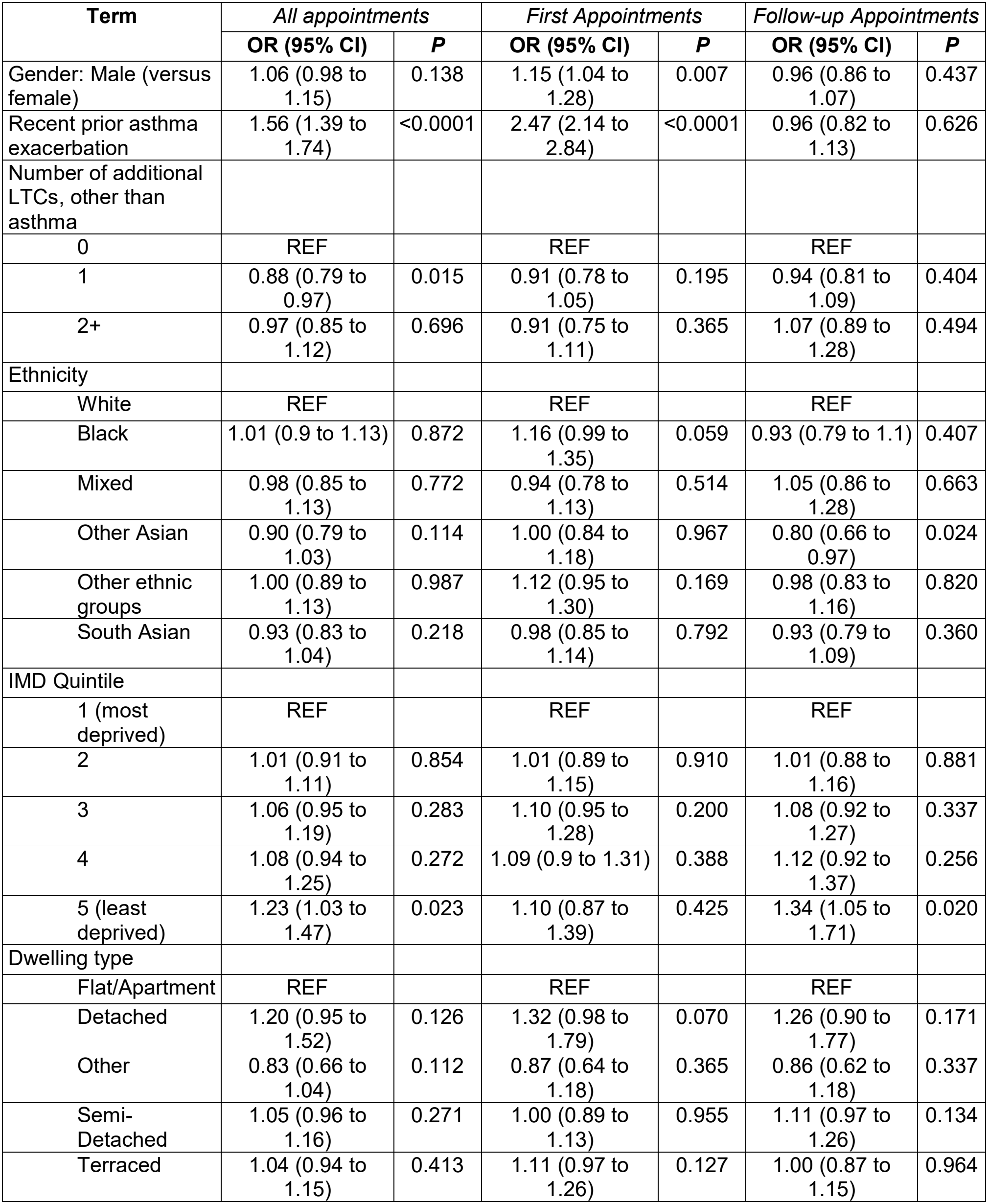
Odds of an outpatient appointment being booked as virtual, overall, and by appointment type. Derived from hierarchical logistic multivariable regression models with a random intercept for patient and a random intercept for treatment specialty. Models were adjusted for all terms in the table, and age. REF = reference category.

Subgroup analysis was performed according to the type of appointment (first or follow-up) (**Table 2**). Within first appointments, odds of the booked appointment being virtual were higher with older age up to approximately ten years (**Supplementary Figure S1**), for males than females, and for patients with a previous recent exacerbation. Within follow-up appointments, odds of the booked appointment being virtual increased with age between approximately 15 and 20 years (**Supplementary Figure S1**) and were higher in patients resident in the least deprived areas (IMD Quintile five versus one), but were lower for ‘Other Asian’ patients relative to White. No differences were detected across other factors.

### Association between appointment modality and non-attendance

Overall, 10.4% of appointments were missed, including 7.0% of virtual and 11.1% of in-person appointments (*P*<0.0001). Within first appointments, 5.2% of virtual (n=173) and 11.6% of in-person (n=1,800) were missed. Within follow-up appointments, 8.0% of virtual (n=492) and 10.8% of in-person (n=4,078) were missed.

Of the 13,077 patients, 9,498 (72.6%) missed zero appointment, 2,218 (17.0%) missed one, and 1,361 (10.4%) missed two or more. The 644 patients (4.9% of all CYP) who missed three or more appointments accounted for 44.2% of all missed appointments.

Prior to Inverse Probability of Treatment Weighting (IPTW), in hierarchical models adjusted for patient characteristics (**Table 3**), virtual appointments were associated with 44.6% (95%CI: 38.8 to 49.9%, *P*<0.0001) lower odds of being missed. This corresponded to a 3.1 percentage-point (95%CI: 2.6 to 3.6, *P*<0.0001) lower non-attendance rate for virtual appointments in marginal effect estimates conditional on random effects set to zero. This estimate differed when stratified by appointment type, at 55.8% (95%CI: 46.2 to 63.7%, *P*<0.0001) and 35.9% (95%CI: 27.7 to 43.1%, *P*<0.0001) lower odds for first and follow-up appointments, respectively.

**Table 3:** Odds of an outpatient appointment non-attendance, overall, and stratified by appointment type and modality. Derived from hierarchical logistic multivariable regression models with a random intercept for patient and a random intercept for treatment specialty. Models were adjusted for all terms in the table, and age, with the exception of modality for the virtual and in-person models. REF = reference category.

| **Term** | *All appointments* |  | *First appointments* |  | *Follow-up appointments* |  | *Virtual* |  | *In-person* |  |
|  | **OR (95% CI)** | ***P*** | **OR (95% CI)** | ***P*** | **OR (95% CI)** | ***P*** | **OR (95% CI)** | ***P*** | **OR (95% CI)** | ***P*** |
|---|---|---|---|---|---|---|---|---|---|---|
| Mode: Virtual (versus in-person) | 0.55 (0.50 to 0.61) | <0.0001 | 0.44 (0.36 to 0.54) | <0.0001 | 0.64 (0.57 to 0.72) | <0.0001 | - | - | - | - |
| Gender: Male (versus female) | 1.08 (0.99 to 1.18) | 0.083 | 1.08 (0.94 to 1.23) | 0.275 | 1.10 (0.99 to 1.22) | 0.082 | 0.92 (0.74 to 1.15) | 0.453 | 1.1 (1.00 to 1.21) | 0.040 |
| Recent asthma Exacerbation | 1.17 (1.03 to 1.32) | 0.016 | 1.47 (1.21 to 1.77) | <0.0001 | 1.03 (0.88 to 1.21) | 0.674 | 0.86 (0.61 to 1.22) | 0.406 | 1.24 (1.09 to 1.42) | 0.002 |
| Number of additional LTCs |  |  |  |  |  |  |  |  |  |  |
| 0 | REF |  | REF |  | REF |  | REF |  | REF |  |
| 1 | 0.98 (0.87 to 1.11) | 0.758 | 1.06 (0.88 to 1.28) | 0.517 | 0.93 (0.81 to 1.07) | 0.321 | 0.88 (0.66 to 1.18) | 0.408 | 0.98 (0.87 to 1.12) | 0.790 |
| 2+ | 1.24 (1.07 to 1.44) | 0.004 | 1.29 (1.03 to 1.62) | 0.025 | 1.18 (0.99 to 1.41) | 0.064 | 1.12 (0.81 to 1.56) | 0.482 | 1.23 (1.04 to 1.44) | 0.014 |
| Ethnicity |  |  |  |  |  |  |  |  |  |  |
| White | REF |  | REF |  | REF |  | REF |  | REF |  |
| Black | 1.25 (1.10 to 1.42) | 0.001 | 1.29 (1.07 to 1.57) | 0.009 | 1.21 (1.04 to 1.41) | 0.012 | 1.04 (0.76 to 1.43) | 0.801 | 1.28 (1.12 to 1.47) | <0.0001 |
| Mixed | 1.30 (1.11 to 1.52) | 0.001 | 1.27 (1.00 to 1.62) | 0.053 | 1.33 (1.10 to 1.61) | 0.003 | 0.93 (0.62 to 1.40) | 0.742 | 1.34 (1.13 to 1.59) | 0.001 |
| Other Asian | 0.82 (0.70 to 0.95) | 0.008 | 0.74 (0.59 to 0.93) | 0.011 | 0.90 (0.75 to 1.08) | 0.246 | 0.97 (0.66 to 1.41) | 0.870 | 0.81 (0.69 to 0.95) | 0.010 |
| Other ethnic groups | 1.01 (0.88 to 1.15) | 0.927 | 1.02 (0.83 to 1.26) | 0.832 | 0.99 (0.84 to 1.16) | 0.902 | 1.07 (0.77 to 1.50) | 0.681 | 1.00 (0.86 to 1.15) | 0.956 |
| South Asian | 0.83 (0.73 to 0.95) | 0.006 | 0.85 (0.69 to 1.03) | 0.097 | 0.83 (0.71 to 0.98) | 0.023 | 0.89 (0.64 to 1.24) | 0.480 | 0.82 (0.72 to 0.95) | 0.006 |
| IMD Quintile |  |  |  |  |  |  |  |  |  |  |
| 1 (most deprived) | REF |  | REF |  | REF |  | REF |  | REF |  |
| 2 | 0.93 (0.84 to 1.04) | 0.215 | 0.93 (0.79 to 1.10) | 0.396 | 0.91 (0.80 to 1.04) | 0.159 | 1.05 (0.80 to 1.39) | 0.701 | 0.94 (0.84 to 1.05) | 0.283 |
| 3 | 0.81 (0.71 to 0.92) | 0.001 | 0.85 (0.70 to 1.04) | 0.112 | 0.79 (0.68 to 0.93) | 0.003 | 0.97 (0.70 to 1.33) | 0.843 | 0.81 (0.70 to 0.93) | 0.002 |
| 4 | 0.88 (0.75 to 1.03) | 0.118 | 0.89 (0.70 to 1.14) | 0.363 | 0.87 (0.72 to 1.05) | 0.156 | 0.99 (0.67 to 1.47) | 0.972 | 0.88 (0.74 to 1.04) | 0.139 |
| 5 (least deprived) | 0.55 (0.44 to 0.68) | <0.0001 | 0.43 (0.30 to 0.62) | <0.0001 | 0.60 (0.46 to 0.78) | <0.0001 | 0.45 (0.24 to 0.83) | 0.011 | 0.56 (0.44 to 0.71) | <0.0001 |
| Dwelling type |  |  |  |  |  |  |  |  |  |  |
| Flat/Apartment | REF |  | REF |  | REF |  | REF |  | REF |  |
| Detached | 0.77 (0.58 to 1.03) | 0.077 | 0.78 (0.51 to 1.20) | 0.260 | 0.75 (0.53 to 1.07) | 0.112 | 0.59 (0.28 to 1.26) | 0.171 | 0.81 (0.59 to 1.10) | 0.173 |
| Other | 0.88 (0.69 to 1.13) | 0.311 | 1.03 (0.71 to 1.49) | 0.862 | 0.80 (0.60 to 1.08) | 0.147 | 0.86 (0.45 to 1.64) | 0.649 | 0.90 (0.69 to 1.17) | 0.440 |
| Semi-Detached | 0.84 (0.75 to 0.93) | 0.001 | 0.80 (0.68 to 0.94) | 0.008 | 0.84 (0.74 to 0.95) | 0.006 | 0.71 (0.54 to 0.93) | 0.012 | 0.85 (0.76 to 0.96) | 0.006 |
| Terraced | 0.86 (0.77 to 0.96) | 0.009 | 0.82 (0.69 to 0.97) | 0.024 | 0.88 (0.77 to 1.01) | 0.062 | 0.76 (0.57 to 1.00) | 0.051 | 0.87 (0.77 to 0.98) | 0.019 |

In the construction of IPTW models, the dataset was inspected and complete separation in modality was detected for 29 specialties, preventing model convergence. After removing these specialties, 61,344 appointments across 115 specialties were retained to construct the final models. Ultimately, an effective sample size of 56,633 (92.3%) was reached overall, or 14,796 (83.0%) for first and 39,802 (93.0%) for follow-up appointments. Following weighting, absolute mean differences for all covariates were below 0.1 (**Supplementary Appendix Figures S2-S4**). Weight distributions showed overlap between in-person and virtual appointments (**Supplementary Appendix Figure S5**).

In IPTW models with random intercepts for patient and specialty, virtual appointments were associated with 38.5% (95%CI: 31.8 to 44.5%, *P*<0.0001) lower odds of being missed, corresponding to a marginal effect estimate of a 2.5 percentage-point (95%CI: 2.0 to 2.9) lower non-attendance rate. This effect differed when stratified by appointment type: odds of non-attendance for virtual appointments were 45.1% (95%CI: 27.1 to 58.7%, *P*<0.0001) and 34.5% (95%CI 25.5 to 42.4%, *P*<0.0001) lower for first and follow-up appointments, respectively.

### Associations between patient characteristics and appointment non-attendance

Hierarchical logistic regression models for the odds of non-attendance were adjusted for patient characteristics and appointment modality, with random intercepts for patient and treatment specialty (**Table 3**). Overall, odds of missed appointment were higher with increasing age over approximately 10 years (**Supplementary Figure S6**), a recent history of asthma exacerbations, two or more additional LTCs versus none, and for Black or Mixed patients relative to White. Odds of missed appointments were lower for CYP living in Semi-Detached or Terraced dwellings relative to Apartments, South Asian patients (relative to White), and for IMD Quintile five versus one.

Within first appointments, there were higher non-attendance odds with a recent asthma exacerbation, two or more additional LTCs, and for Black patients relative to White (**Table 3**). Odds were lower for more affluent patients, Other Asian patients versus White, and for residents of Semi-Detached or Terraced housing relative to Apartments. Within follow-up appointments, non-attendance odds were higher for Black and Mixed patients relative to White (**Table 3**). Odds were lower for more affluent patients, South Asian patients versus White, and for residents of Semi-Detached housing relative to Apartments. For both first and follow-up appointments, non-attendance increased with older age from approximately ten years (**Supplementary Figure S6**).

Subgroup analysis was performed according to the mode of appointment (**Table 3**). For virtual appointments, non-attendance odds increased with older age between approximately 10 and 20 years (**Supplementary Figure S7**), while odds of non-attendance were lower in IMD Quintile five versus one and for patients living in semi-detached housing relative to flats/apartments. The SD of the random intercepts were 1.25 and 0.62 for patient and treatment specialty, respectively.

For in-person appointments, non-attendance increased with older age (**Supplementary Figure S7**), and were higher with male patients, recent asthma exacerbation, two or more additional LTCs versus zero, and for Black or Mixed patients relative to White. For in-person appointments, odds of non-attendance were lower for IMD Quintiles three and five relative to one, for residents of semi-detached or terraced properties relative to apartment dwellers, and for Other Asian and South Asian patients relative to White patients. The SD of the random intercepts were 1.31 and 0.26 for patient and treatment specialty, respectively.

An interaction term between modality and each patient characteristic was fitted; this interaction model improved fit over the non-interaction model (*P*=0.008), with likelihood-ratio tests indicating significant modality interactions for gender (*P*=0.005) and age (*P*=0.020), but not for recent exacerbation, additional LTCs, ethnicity, IMD, or property type. Estimates for virtual appointments may also have lower precision due to fewer non-attendance events (n = 658) compared with in-person appointments (n = 5,781).

## Discussion

In this study of 13,077 CYP with a history of asthma in Northwest London, virtual outpatient appointments were associated with higher attendance than in-person appointments. Overall, 10.4% of outpatient appointments were missed and 15.1% were booked or occurred as virtual. Virtual appointments were missed less frequently than in-person appointments (7.0 vs 11.1%) and were associated with 38.5% lower odds of non-attendance overall, with 45.1% and 34.5% lower odds for first and follow-up appointments, respectively. While sociodemographic differences in the likelihood of receiving a virtual appointment were relatively limited, there were substantial sociodemographic differences in non-attendance. Residence in areas of the most affluent quintile was generally associated with lower non-attendance across both modalities and appointment types. However, while virtual non-attendance was associated with older age, in-person non-attendance was additionally associated with male gender, recent asthma exacerbation, having multiple additional LTCs, and Black or Mixed ethnicity, although evidence of effect modification by modality was limited to age and gender only. These findings suggest that although virtual appointments were associated with higher overall attendance, sociodemographic inequalities were observed across both modalities.

The finding that virtual appointments were associated with lower non-attendance is consistent with some evidence from paediatric asthma services.^13^ NHS England recognises that non-attendance is a complex problem influenced by factors both within and outside a patient and their family’s control, including difficulties with appointment information, transport, caring responsibilities, and difficulties cancelling or rearranging appointments.^14^ CYP with asthma additionally face the burden of their disease which may create additional barriers to attendance;^10^ or conversely, CYP with poorly controlled asthma may be those with more limited engagement with healthcare. Virtual appointments may remove some barriers to attendance by reducing travel requirements and allowing parents or carers to participate without taking time away from work or other responsibilities.^13,14^ The stronger association between virtual modality and attendance for first appointments may reflect that the convenience of virtual attendance is particularly important for initial consultations. More broadly, evidence supports the feasibility of virtual and digitally enabled care as a component of asthma management for CYP, alongside in-person attendances that are necessary for many test and physical examinations.^15–17^ However, further research is required to understand whether these findings generalise to non-urban settings or other patient populations.

These findings are consistent with broader evidence that non-attendance is demographically patterned rather than being distributed uniformly across the population. A 2024 systematic review and meta-analysis of 17 studies including 27,023 children with asthma found that teenagers had higher odds of non-attendance than younger children (OR 1.26, 95% CI 1.06 to 1.49).^6^ Our finding of increasing non-attendance from approximately 10 years is therefore consistent with evidence that non-attendance becomes more likely during adolescence, potentially reflecting increasing independence from parents and carers, competing school and social commitments, and differences in engagement with healthcare.^18^ The 2024 paper also reports that non-White ethnicity was associated with greater non-attendance (OR 1.51, 95% CI 1.04 to 2.18).^6^ The present study extends this work by further disaggregating non-White ethnicities. We found higher overall non-attendance for Black and Mixed ethnicity patients relative to White patients, but lower non-attendance amongst Asian patients from Other Asian backgrounds. While previous research has identified ethnic differences in outpatient non-attendance,^6,12^ the mechanisms underlying these differences are unclear and likely to be multifactorial. The factors associated with receiving a virtual appointment also differed by appointment type. These differences may reflect variation in referral pathways, clinical requirements, and specialty case mix.

The sociodemographic patterns of non-attendance differed by appointment modality. Living in a more affluent area or semi-detached housing was associated with lower non-attendance for both virtual and in-person appointments, as previously observed.^12,19,20^ Ethnicity and clinical characteristics, including multimorbidity and recent exacerbations, were associated with non-attendance only for in-person appointments, although this does not necessarily indicate that associations for these factors differed significantly by modality. Variation by property type may reflect differences in socioeconomic circumstances not fully captured by area-level deprivation. NHS England identifies deprivation and financial difficulties as associated with missed outpatient appointments and emphasises that approaches to reducing non-attendance should account for health inequalities.^14^

Having multiple additional LTCs and a recent asthma exacerbation were associated with higher odds of a missed appointment, which may reflect that these patients had greater clinical needs or more complex patterns of healthcare use. The 2024 systematic review and meta-analysis found that non-attendance among children with asthma was associated with an increased risk of subsequent acute asthma events, highlighting the potential clinical importance of missed appointments in this population.^6^ Our finding therefore identifies recent asthma morbidity as a potentially useful marker of vulnerability to non-attendance, although it does not establish that exacerbations cause missed appointments or the reverse. Given the greater healthcare needs associated with recent exacerbations and the reported relationship between non-attendance and subsequent acute asthma events,^6^ linked primary and secondary care data could potentially support identification of higher-risk patients. However, evidence suggests that communication between primary and secondary care on outpatient non-attendance by children is poor.^19^ Further research is therefore needed to establish whether targeted interventions based on previous non-attendance or recent asthma morbidity improve attendance and clinical outcomes.

The finding of little demographic difference in appointment modality should not be interpreted as evidence that digital exclusion is absent, or that virtual appointments are equally accessible or acceptable to all families. Important factors such as privacy concerns and confidence using digital services are known to vary demographically but were not captured in our data.^8,9,21^ Our data also did not directly capture clinical severity, nor the reason for appointment or clinician, patient, or caregiver preferences. Therefore, there is likely residual confounding as to selection into a virtual modality and for non-attendance, and this analysis cannot determine if a virtual appointment was clinically appropriate. Furthermore, appointment modality represents only one part of the pathway through which healthcare is increasingly digitised. NHS England has emphasised that services should consider digital barriers alongside broader social and practical barriers when attempting to reduce non-attendance.^14^ Also, virtual appointments here were likely predominantly telephone, and so findings may not generalise to video-based services. Thus, relatively similar rates of virtual appointment use across demographic groups do not necessarily imply equivalent ability to access or benefit from virtual appointments.

The concentration of non-attendance among a relatively small group has implications for intervention. Although 27.4% of CYP missed at least one appointment, the 4.9% of all CYP who missed three or more appointments accounted for 44.2% of all missed appointments. This is consistent with previous evidence that prior non-attendance predicts subsequent missed appointments.^22^ It suggests that targeted interventions for recurrent non-attenders could address a substantial proportion of missed appointments. This concentration also indicates that appointment-level patterns observed in these data are heavily shaped by a small subgroup of frequent non-attenders.

In conclusion, among CYP with a history of asthma receiving secondary outpatient care, virtual appointments were associated with lower non-attendance than in-person appointments. Sociodemographic inequalities in non-attendance remained evident and non-attendance was concentrated among a relatively small group of patients. Virtual appointment use should be considered alongside clinical appropriateness and wider strategies to address barriers to attendance.

## Methods

### Study Design

Observational study of outpatient appointment records of all treatment specialties between 1^st^ April 2025 and 31^st^ March 2026 (the ‘study period’), adhering to STROBE guidelines.^23^ The study population comprised CYP aged <25 years on 1^st^ April 2025 and registered with a GP practice in Northwest London for at least the study period, with a history of asthma (defined as a recorded asthma diagnosis at any point in the patient’s primary care record up to the study start date).

### Data sources

This study used the Discover database of linked electronic healthcare records in the Northwest London GP-registered population (WSIC).^24^ This database covers 95% of the Northwest London population and includes patient demographic information, primary care data of electronic healthcare records of Read and SNOMED CT code history, and outpatient appointments, linked by a pseudo-anonymised patient identifier.^25^ Asthma diagnoses were identified from the WSIC-derived LTCs table, itself based on Quality and Outcome Frameworks diagnosis SNOMED CT codes within primary care records. Outpatient appointment data had undergone cleaning according to standard procedures for secondary uses service datasets. Definitions for appointment attendance outcome (i.e., attended, missed/did-not-attend, or cancelled), modality (i.e., virtual or in-person), and type (i.e., first or follow-up) were therefore predefined. First appointments are those which mark a new episode of care. Virtual appointments were described in the dataset as ‘telemedicine’, without further distinction into a specific virtual modality, although they were likely to be largely telephone contacts. Appointment modality was as booked for missed appointments and as occurred for attended appointments.

### Data preparation

Outpatient appointment activity for the study population was drawn from secondary care records spanning all treatment specialties (n=145) and provider organisations (n=125). Of 33,517 CYP with a history of asthma, 13,606 had at least one recorded outpatient appointment during the study period, comprising 83,118 appointments in total. Appointments were retained if they had an attendance status of ‘attended’ or ‘missed/did-not-attend’, while administrative appointments were excluded. Cancellations (n = 20,353, of which 7.4% were booked as virtual) were excluded because reporting was incomplete across Trusts, with only 53/125 recording any cancellations, and cancellations reflect distinct processes from missed attendance. Ultimately, 62,640 (75.4%) appointments for 13,077 (96.1%) patients were included in the final dataset. As asthma morbidity and its management may affect CYP and their families’ ability to attend appointments more generally, this analysis examined outpatient attendance across specialties rather than restricting to asthma-specific appointments.

### Patient Characteristics

Patient characteristics included their age as of 1^st^ April 2025, gender, ethnicity, deprivation level, property type, number of long-term conditions, and history of asthma exacerbations. Deprivation level was defined by the IMD Quintile of the patient’s postcode and ranged from one (most deprived) to five (most affluent). Property type was included as an individual-level proxy for socioeconomic factors and living conditions directly tied to a patient’s specific Unique Property Reference Number. The number of LTCs (other than asthma) included diagnoses of 30 potential conditions recorded at or before 1^st^ April 2025 as compiled by the WSIC team (**Supplementary Appendix Page 2**).

Asthma exacerbations were defined using emergency care data, primary care SNOMED records ^26^ and admitted patient care (APC) spells associated with J45X or J46X ICD-10 codes. For each appointment, records of an asthma exacerbation in the previous year for the patient were retained and binarized into ‘any exacerbations’ or ‘none’ for regression analyses.

### Statistical analysis

Patterns of non-attendance were described across patient and appointment characteristics (modality, type, and specialty). Continuous data were summarised using mean and standard deviation (SD).

Models included the 12,920 (98.8%) patients with complete information for demographic variables, including a total of 61,719 appointments and 144 specialties. Age was modelled as a natural cubic spline with five knots placed at quantiles (internal knots at 12, 16, and 21 years).

To assess whether the odds of a virtual versus in-person appointment (missed or attended) varied by patient characteristics, a hierarchical logistic regression model was fitted and adjusted for patient characteristics. To account for clustering by patient and specialty, random intercepts for each were included.

The association between appointment modality and the odds of non-attendance was estimated. First, a logistic regression model was fit, adjusted for appointment modality and patient characteristics, and with random intercepts by patient and specialty. Second, as assignment to a virtual appointment was not random with respect to patient characteristics, IPTW was used to derive an adjusted estimate of the association between modality and attendance. A propensity model predicting the likelihood of a virtual appointment, using patient characteristics and appointment specialty as predictors, was used to generate stabilised weights. These weights were inspected for extreme values and 99^th^ percentile truncation was performed; summaries of weights before and after truncation are shown in **Supplementary Appendix Table S1**. The weights were then applied in a weighted outcome model with appointment modality as the sole predictor and random intercepts for patient and specialty.

Analyses, including IPTW, were also conducted separately by appointment type. Additionally, to assess whether associations between patient characteristics and the odds of a missed versus attended appointment varied by modality, models of non-attendance were also created separately for virtual and in-person appointments. These subgroup analyses were conducted given previous evidence that attendance, and associates of attendance, can vary by both appointment type and modality.^12^

All models were assessed for multicollinearity using generalised variance inflation factors and none was detected. Effect estimates and 95% confidence intervals (CI) were obtained from regression models. Where helpful for interpretability, marginal effect estimates were produced to visualise differences in outcomes across focal predictors. Analyses were performed using R version 4.6.0,^27^ using the tidyverse,^28^ glmmTMB,^29^ and ggeffects packages.^30^

## Data availability

Restrictions apply to the availability of the data used in this study. Deidentified data were accessed within the Discover-NOW secure analytical environment under an approved data access agreement via the Data Access Committee on 21^st^ May 2026 (ID-520). Researchers wishing to request access to the data may apply to the Northwest London Data Access Committee subject to governance and ethical approval.

## Code availability

The R analysis scripts and synthetic dummy data are available at https://github.com/kerrg916/Asthma-DNA-NWL.

## Acknowledgements

GK and ALN are supported by the National Institute of Health and Care Research (NIHR) Patient Safety Research Collaboration (PSRC) of Northwest London; ALN and BH are supported by the NIHR Applied Research Collaboration (ARC) London. The views expressed in this article are those of the authors and do not necessarily reflect the views of the NIHR or Department of Health and Social Care. The NIHR had no role in the design of the study; in the collection, analysis, or interpretation of data; in the writing of the manuscript; or in the decision to submit it for publication.

## Author contributions

GK: Conceptualisation, Methodology, Software, Data curation, Investigation, Formal analysis, Visualisation, Writing – original draft, Writing – review & editing. ALN: Supervision, Methodology, Writing – review & editing. BH: Methodology, Writing – review & editing. All authors read and approved the final manuscript.

