## Supplementary Appendix for "Non-Attendance at Virtual and In-person Outpatient Appointments Among Children and Young People with a History of Asthma: an Observational Study"

**Contents**

| Long-terms condition list | ……….…………………………………………………………….…………………….1 |
| --- | --- |
| Tables | ……….…………………………………………………………….…………………….2 |
| Figures | ……….…………………………………………………………….…………………….3 |

**Long Term Conditions list**

Potential long-term conditions included:

Anxiety

Ataxia

Atrial fibrillation

Cancer

Cerebral palsy

Chronic Heart Disease

High cholesterol

Chronic Kidney Disease

Chronic Obstructive Pulmonary Disease

Dementia

Depression

Diabetes

Encephalitis

Epilepsy

Essential tremor

Heart failure

Huntington’s disease

Hypertension

Hypothyroidism

Ischaemic heart disease

Learning disability

Mental health disorder

Multiple sclerosis

Non-diabetic hyperglycaemia

Obesity

Palliative care

Parkinsons disease

Peripheral arterial disease

Rheumatoid arthritis

Stroke/TIA

Transverse myelitis

These are based on a WSIC-derived long-terms condition table. Long-term conditions with a diagnosis date prior to 1^st^ April 2025 were retained.

**Tables**

**Supplementary Table S1 –** Summaries of inverse probability of treatment weights before and after 99^th^ percentile truncation.

| **Appointment Type** | **Before Truncation** | | | **After Truncation** | | |
| --- | --- | --- | --- | --- | --- | --- |
|  | **Range** | **Median (IQR)** | **Mean (SD)** | **Range** | **Median (IQR)** | **Mean (SD)** |
| Overall | 0.16 to 185.92 | 0.93  (0.87 to 1.06) | 1.00  (75.57) | 0.16 to 2.40 | 0.93  (0.87 to 0.97) | 0.97  (0.73) |
| First | 0.22 to 73.76 | 0.86  (0.83 to 1.00) | 1.01  (29.79) | 0.22 to 3.41 | 0.86  (0.83 to 1.00) | 0.96  (1.11) |
| Follow-up | 0.15 to 382.39 | 0.94  (0.88 to 1.04) | 1.00  (155.79) | 0.15 to 2.25 | 0.94  (0.88 to 1.04) | 0.97  (0.68) |

**Figures**

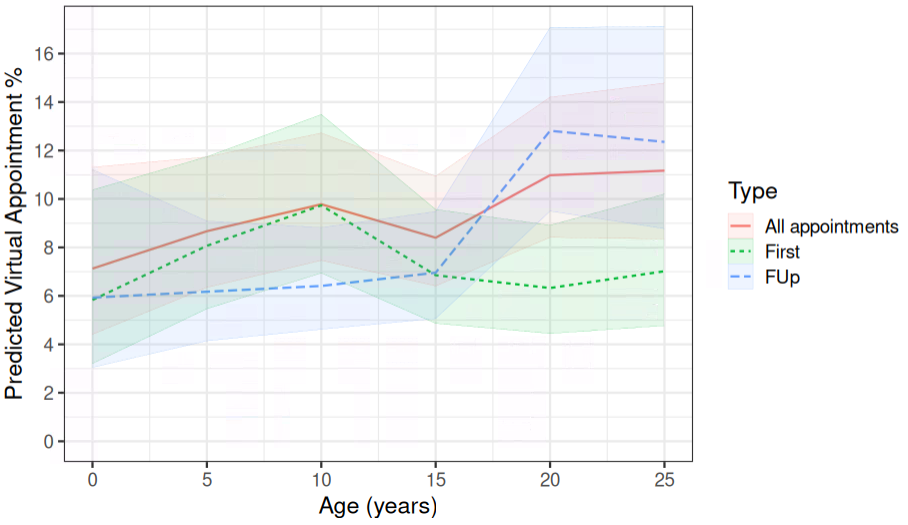

**Supplementary Figure S1** – Predicted percentage of appointments booked as virtual across patient ages, overall and by appointment type. Shaded regions indicate 95% confidence intervals around predictions. FUp = follow-up. All other predictors were held at their reference categories.

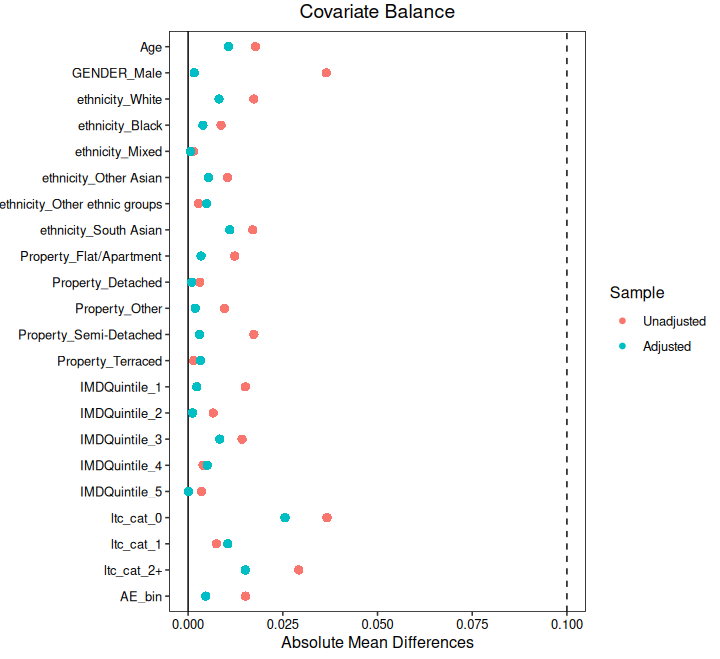

**Supplementary Figure S2 –** Love plot of pre- (unadjusted) and post- (adjusted) weighting absolute standardised mean differences between in-person and virtual appointments. Includes all appointment types. The dashed vertical line indicates the conventional 0.1 threshold for acceptable covariate balance. AE_bin = previous recent asthma exacerbation. Ltc_cat = Long-term conditions category.

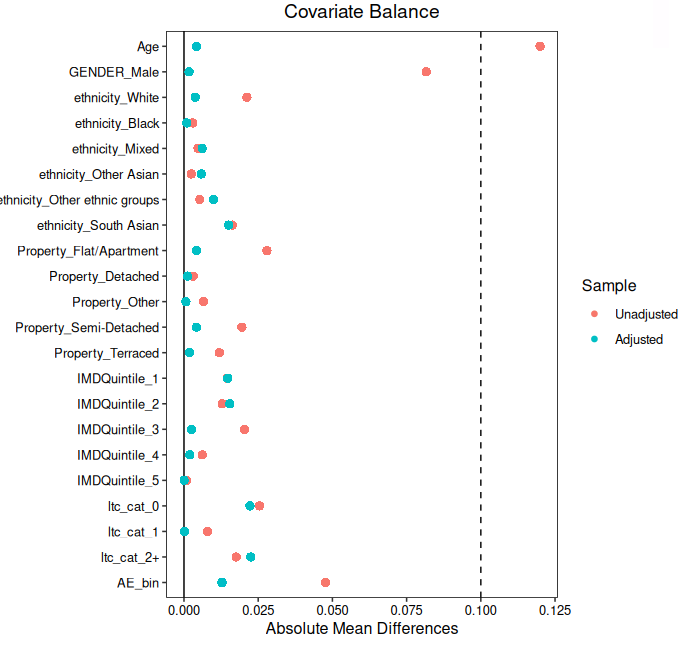

**Supplementary Figure S3 –** Love plot of pre- (unadjusted) and post- (adjusted) weighting absolute standardised mean differences between in-person and virtual first appointments. The dashed vertical line indicates the conventional 0.1 threshold for acceptable covariate balance. AE_bin = previous recent asthma exacerbation. Ltc_cat = Long-term conditions category.

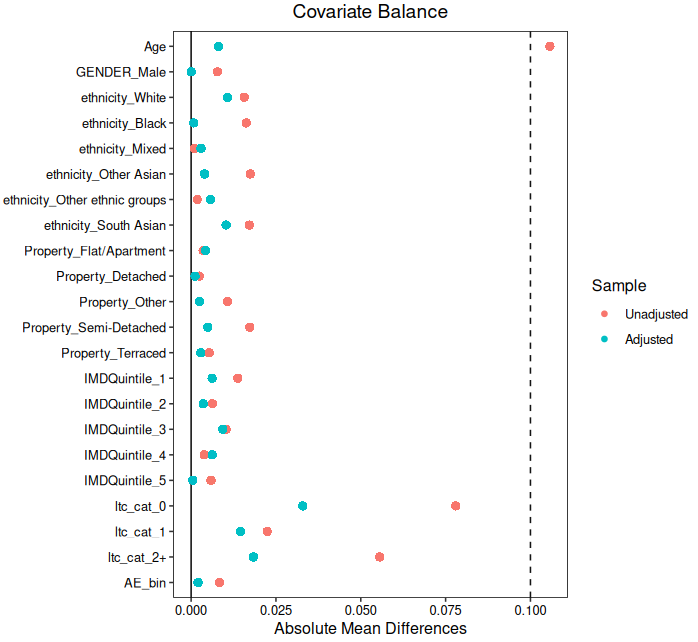

**Supplementary Figure S4 –** Love plot of pre- (unadjusted) and post- (adjusted) weighting absolute standardised mean differences between in-person and virtual follow-up appointments. The dashed vertical line indicates the conventional 0.1 threshold for acceptable covariate balance. AE_bin = previous recent asthma exacerbation. Ltc_cat = Long-term conditions category.

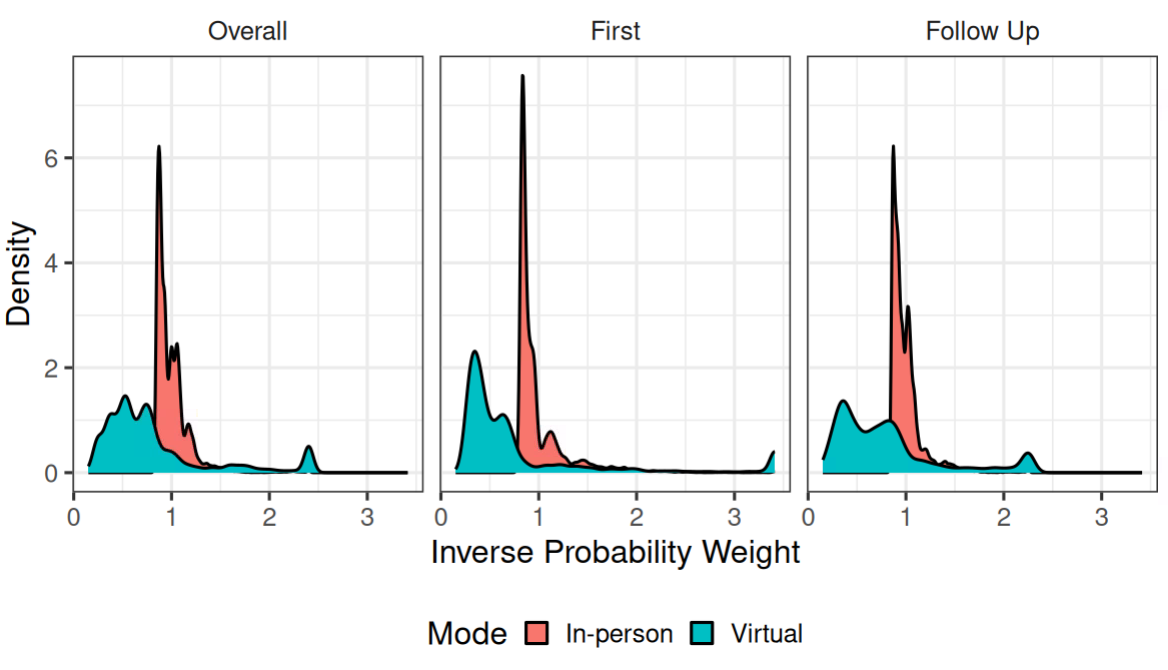

**Supplementary Figure S5 –** Distribution of truncated stabilised inverse probability of treatment weights, by appointment type (overall, first, follow-up) and appointment modality.

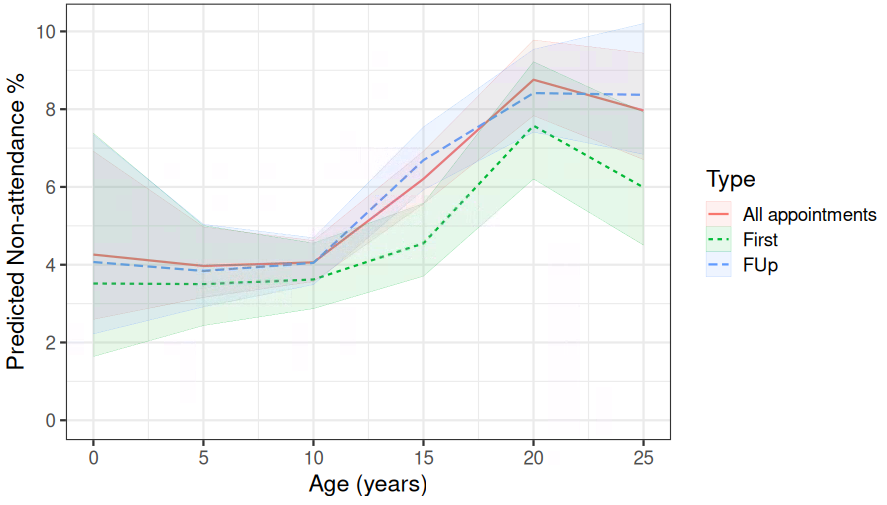

**Supplementary Figure S6** - Predicted percentage of appointments missed across patient ages, overall and by appointment type. Shaded regions indicate 95% confidence intervals around predictions. FUp = follow-up. All other predictors were held at their reference categories.

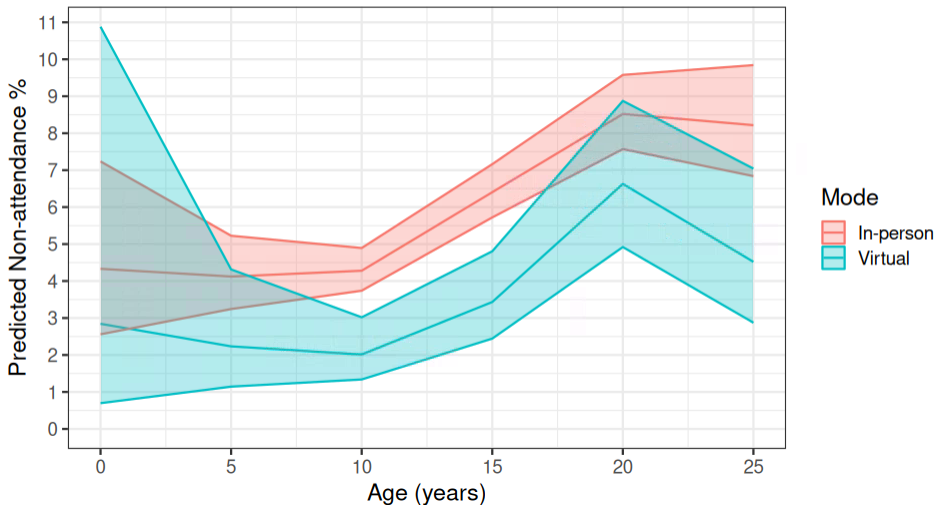
 **Supplementary Figure S7** - Predicted percentage of appointments missed across patient ages by appointment modality. Shaded regions indicate 95% confidence intervals around predictions. All other predictors were held at their reference categories.
